# Effect of Perioperative Venlafaxine on Postoperative Pain and Opioid Consumption Following Primary Total Knee Arthroplasty: A Randomized Clinical Trial

**DOI:** 10.64898/2026.11.28.26368898

**Authors:** Sarah Jingying Zhang, Kerstin Kolodzie, Brigita Denissa Widiarto, Khuzaima Rangwalla, Erik Hansen, Matthias Behrends, Po-Yi Paul Su

## Abstract

**Background:** Evidence for perioperative serotonin–norepinephrine reuptake inhibitors (SNRIs) in joint arthroplasty has focused on duloxetine. We assessed whether low-dose venlafaxine, a generic SNRI not previously studied after total knee arthroplasty (TKA), begun on the day of surgery, reduces opioid consumption and pain.

**Methods:** Single-center, randomized, double-blinded, placebo-controlled trial. Adults undergoing primary TKA under spinal anesthesia were randomized 1:1 to extended-release venlafaxine 37.5 mg or placebo once daily for 7 days, supplementing standardized multimodal analgesia. The primary outcome was opioid consumption in morphine milligram equivalents (MME) on postoperative day 1 (POD1). Secondary outcomes, analyzed with exploratory mixed-effects models, included opioid consumption through POD7, pain severity and satisfaction through 3 months, patient-reported outcomes, and adverse events.

**Results:** Of 100 randomized participants, 79 received the allocated intervention and were analyzed (venlafaxine 40, placebo 39). POD1 opioid consumption did not differ significantly (22.50 vs 30.83 mg MME; difference −8.33, 95% CI −19.69, 3.02; P = 0.15). In exploratory analyses, venlafaxine was associated with lower opioid consumption across POD1–7 (−10.9 mg MME, 95% CI −21.0, −0.9; P = 0.03), lower pain severity (−0.9 points on a 0–10 scale, 95% CI −1.4, −0.3; P < 0.01), and higher satisfaction with pain control (+10.4 points on a 0–100 scale, 95% CI 2.8, 17.9; P < 0.01). Patient-reported outcomes and adverse-event rates did not differ.

**Conclusions:** Day-of-surgery venlafaxine did not reduce POD1 opioid consumption, the primary outcome. Exploratory analyses favored venlafaxine during the first postoperative week, with similar adverse-event rates.

**Trial registration:** ClinicalTrials.gov NCT05023278 (registered July 19, 2021)

## 1. Introduction

Total knee arthroplasty (TKA) is among the most frequently performed major orthopedic procedures in the United States [1]. Despite advances in perioperative care, 30–40% of patients report inadequate acute pain relief, and more than 20% develop persistent postsurgical pain beyond 3 months [2,3]. Poorly controlled pain can delay mobilization and rehabilitation and adversely affect recovery and quality of life [3].

Opioids have historically anchored postoperative pain management but have important limitations after TKA. They provide poor relief of movement-evoked pain, the predominant complaint after arthroplasty, and carry risks of nausea, vomiting, constipation, urinary retention, respiratory depression, cognitive impairment, and dependence [4]. Contemporary multimodal regimens have substantially reduced opioid requirements, but which agents add benefit beyond the established backbone of regional anesthesia, nonsteroidal anti-inflammatory drugs, and acetaminophen remains under active investigation [5].

Serotonin-norepinephrine reuptake inhibitors (SNRIs) are established first-line agents in neuropathic pain [6] and enhance endogenous pain regulation by increasing serotonergic and noradrenergic signaling within descending inhibitory pathways [7]. Systematic reviews of perioperative SNRI use report analgesic and opioid-sparing effects [8]. This evidence is confined almost entirely to duloxetine, so whether these effects are specific to that drug or shared across the class is unknown.

Venlafaxine belongs to the same drug class but has not been rigorously evaluated after surgery. The two drugs differ pharmacologically: duloxetine inhibits both serotonin and norepinephrine reuptake across its usual therapeutic range, whereas venlafaxine’s engagement of the norepinephrine transporter is dose-dependent [9,10]. Preclinical data indicate that spinal serotonergic mechanisms alone are sufficient to produce antinociception even without substantial norepinephrine-transporter engagement, which supports evaluating venlafaxine at a low dose [11]. Venlafaxine is an inexpensive generic, administered once daily, and its extended-release formulation reaches peak plasma concentrations within hours of dosing [12]. Because another SNRI started on the day of surgery has reduced opioid consumption within the first postoperative day [13], we started venlafaxine on the day of surgery without preoperative loading. We selected 37.5 mg, the lowest extended-release dose, as a deliberately conservative proof-of-concept regimen, prioritizing tolerability in an older surgical population, as pooled duloxetine data show a near doubling of postoperative drowsiness after arthroplasty [14].

We therefore conducted a randomized, double-blinded, placebo-controlled trial of venlafaxine extended-release 37.5 mg once daily for 7 days after primary TKA. We hypothesized that venlafaxine would reduce postoperative opioid consumption compared with placebo. The primary outcome was cumulative opioid consumption in morphine milligram equivalents during the first 24 postoperative hours, when acute pain is greatest; secondary outcomes extended through the first postoperative week and to 3 months, spanning the interval over which duloxetine trials have reported analgesic benefit [14].

## 2. Patients and methods

### 2.1. Study design and setting

This single-center, parallel-group, randomized, double-blinded, placebo-controlled superiority trial was conducted at the University of California, San Francisco (UCSF) from May 2021 to March 2025. The trial was approved by the UCSF Institutional Review Board (IRB 20-32595) and registered at ClinicalTrials.gov (NCT05023278; https://clinicaltrials.gov/study/NCT05023278) on July 19, 2021. Registration occurred after the enrollment of the first participant on May 10, 2021, due to an administrative delay; two participants had been enrolled at the time of registration. The primary outcome and analysis plan were unchanged from the IRB-approved protocol, and no registered outcomes were modified after registration. All participants provided written informed consent before enrollment. The trial is reported in accordance with the CONSORT 2025 statement. Study data were collected and managed using REDCap electronic data capture tools hosted at UCSF [15,16]. Patients and the public were not involved in the design, conduct, or reporting of this trial.

### 2.2. Study population

Eligible participants were English-speaking adults aged 18–75 years scheduled for primary unilateral TKA under spinal anesthesia. Exclusion criteria were planned general anesthesia; chronic opioid use (regular use for >3 months before surgery); concurrent use of antidepressants (SNRIs, SSRIs, MAOIs, or other agents), triptans, linezolid, or benzodiazepines; allergy or contraindication to study medications; eGFR <30 mL/min/1.73 m²; hepatic insufficiency; uncontrolled hypertension; history of seizures; bleeding disorder or therapeutic anticoagulation; prior same-side knee surgery; body mass index >40 kg/m²; recent falls; ASA physical status IV or greater; pregnancy or breastfeeding; and inability to understand the protocol or provide informed consent.

### 2.3. Randomization and blinding

A pharmacist not otherwise involved in the study generated a 1:1 simple (unrestricted) randomization sequence using the random-number function of Microsoft Excel (Redmond, WA), without blocking or stratification, and concealed it from all investigators and clinical staff. The investigational pharmacy prepared identical-appearing opaque capsules containing venlafaxine extended-release 37.5 mg or placebo. Patients, anesthesia providers, surgeons, data collectors, and the statistician remained blinded until data collection was complete. Research coordinators, who screened and enrolled participants, had no access to the allocation sequence, which was held by the investigational pharmacy.

### 2.4. Intervention

Participants received venlafaxine extended-release 37.5 mg or identical-appearing placebo orally once daily for 7 days, with the first dose 1–2 hours before surgery. Adherence was confirmed by nursing documentation and by patient self-report on postoperative day (POD) 7.

All analyzed participants received a standardized multimodal analgesic regimen, verified from perioperative and medication administration records: spinal anesthesia with hyperbaric bupivacaine 12–15 mg and intrathecal fentanyl 15–20 μg; an ultrasound-guided adductor canal block with 15 mL ropivacaine 0.5%; and scheduled acetaminophen 1000 mg every 8 hours and celecoxib 200 mg every 12 hours unless contraindicated. Oral oxycodone 5–10 mg was available as needed for breakthrough pain.

### 2.5. Outcome measures

The primary outcome was total opioid consumption during the first 24 postoperative hours (POD1), expressed as oral morphine milligram equivalents (MME) using the conversion factors of the 2022 CDC Clinical Practice Guideline (1.5 for oxycodone) [17]. Secondary opioid outcomes were daily MME during the acute postoperative period and opioid use at 3 months.

Inpatient opioid administration was extracted from the electronic medication administration record; post-discharge use was obtained from electronic follow-up surveys.

Pain intensity was rated on a 0–10 numerical rating scale (NRS), and the pain severity score was the mean of four items: least, worst, and average pain in the past 24 hours, and pain at the time of assessment. Satisfaction with pain control was rated on a 0–100 scale. Higher scores indicate greater pain and greater satisfaction, respectively. Both were prespecified in the study protocol.

Functional and global health outcomes were collected electronically at baseline and 3 months through the Department of Orthopedic Surgery’s routine patient-reported outcome program: the Knee injury and Osteoarthritis Outcome Score for Joint Replacement (KOOS Jr., 0–100), the Patient-Reported Outcomes Measurement Information System Global-10 (PROMIS Global-10) Physical and Mental Health T-scores, and the Veterans RAND 12-Item Health Survey (VR-12) Physical and Mental Component Summary scores. For all measures, higher scores indicate better health.

Adverse events, including drowsiness, dizziness, dry mouth, nausea or vomiting, visual disturbance, appetite change, constipation or diarrhea, nervousness, falls, and unusual sweating, were assessed during the 7-day treatment period.

### 2.6. Statistical analysis

The sample size was based on the primary outcome. From a preliminary institutional chart review, we estimated mean POD1 opioid consumption of 20 mg MME in the control group and considered a 35% reduction (7 mg MME) clinically relevant. Assuming a common within-group SD of 10.5 mg MME, 36 evaluable participants per group would provide 80% power at a two-sided alpha of 0.05. Enrollment was increased to 50 participants per group (100 total) to accommodate up to 28% attrition or non-evaluable enrollment. No interim analyses were planned or performed.

The primary outcome was compared using an independent two-tailed Student’s t test. Longitudinal opioid consumption, pain severity, and satisfaction were analyzed with linear mixed-effects models including treatment group, time (categorical), and their interaction as fixed effects and a participant-specific random intercept; for each model we report the average marginal difference between groups and contrasts at each assessment. These outcomes were prespecified as secondary outcomes in the protocol and registration, with assessments registered at 24 hours, 7 days, and 3 months, but their statistical methods were not prespecified, and POD2 assessments were added to characterize the acute trajectory. All secondary analyses are therefore exploratory and hypothesis-generating, and none were adjusted for multiple comparisons. Three-month opioid use was too sparse to model and is summarized descriptively. Functional outcomes were analyzed as change from baseline to 3 months using independent two-tailed t tests, and categorical variables with chi-square or Fisher’s exact tests. All analyses used a modified intention-to-treat population: randomized participants who received at least one dose of study medication. Missing outcome data were not imputed; mixed-effects models used all available observations under a missing-completely-at-random (MCAR) assumption. Statistical significance was defined as two-sided P < 0.05. Analyses were performed using Stata version 18.0 (StataCorp, College Station, TX).

## 3. Results

### 3.1. Patient enrollment and characteristics

From May 2021 to March 2025, 408 patients were assessed for eligibility; 274 did not meet eligibility criteria and 34 declined to participate (Figure 1). Of 100 randomized participants (venlafaxine 49, placebo 51), 21 were excluded after randomization: 10 had surgery canceled or postponed, 7 withdrew consent before surgery, and 4 met study exclusion criteria. Two of the latter were receiving anticoagulant therapy that contraindicated spinal anesthesia, and two underwent robotic-assisted surgery. Exclusions were balanced across arms (venlafaxine 9/49, placebo 12/51) and occurred before any outcome assessment. The analyzed cohort comprised 79 participants who received the allocated intervention (venlafaxine 40, placebo 39), all of whom had complete primary outcome data. Two participants had intraoperative protocol deviations (one venlafaxine subject received epidural anesthesia for bilateral knee arthroplasty; one placebo subject received general anesthesia) and were included in the analysis. Survey response rates were 87.3% (POD1), 92.4% (POD2), 93.7% (POD7), and 82.3% (3 months). Adverse-event data were available for 38 venlafaxine and 37 placebo participants, and paired baseline and 3-month patient-reported outcome data for 63 of 79 participants (79.7%).

**Figure 1.**
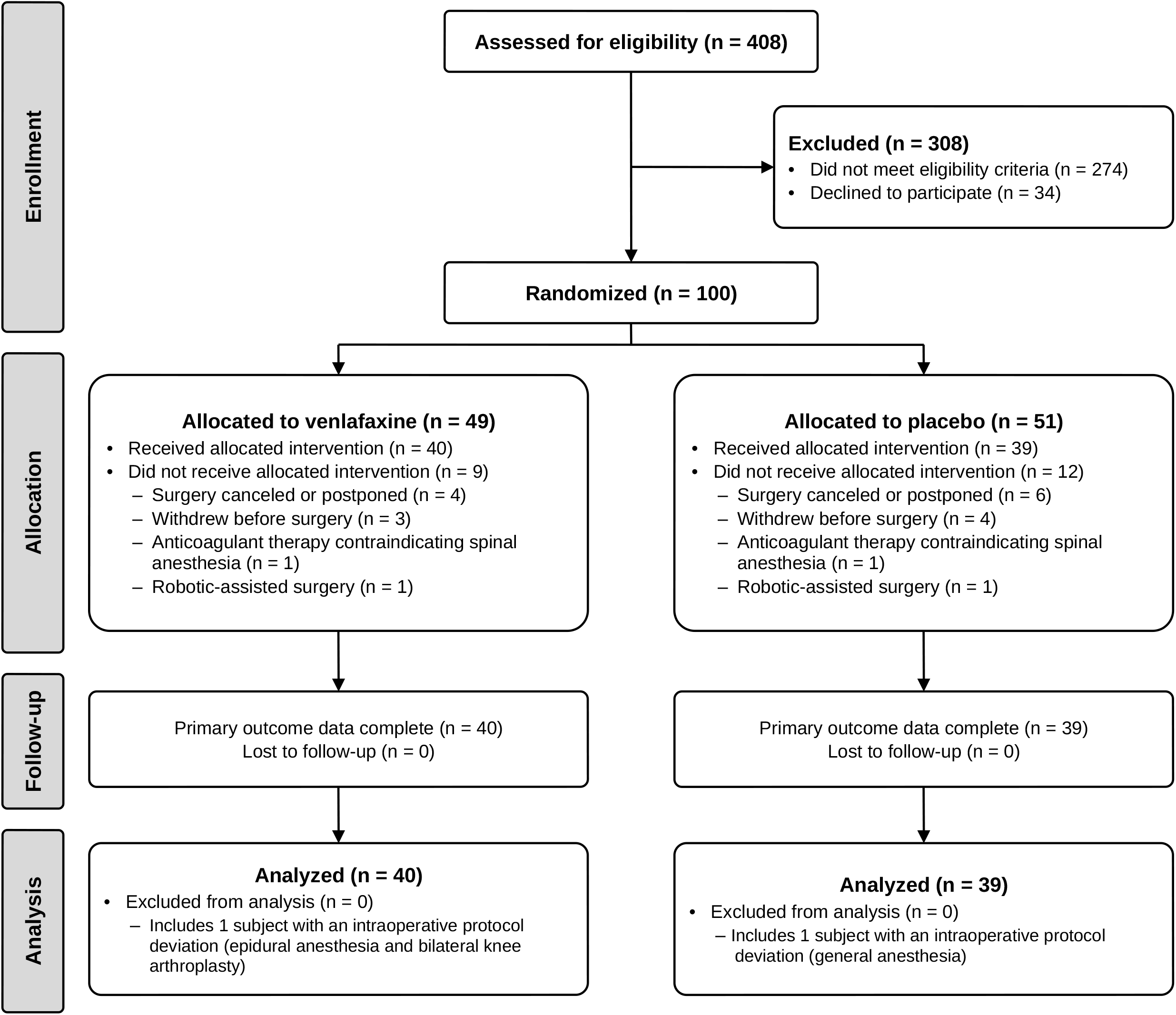
CONSORT flow diagram. The primary analysis used a modified intention-to-treat population (n = 79), comprising all participants who received the allocated intervention, analyzed according to randomized allocation.

Baseline characteristics were comparable between groups (Table 1).

**Table 1.** Baseline patient characteristics.

| **Characteristic** | **Venlafaxine<br>(n = 40)** | **Placebo<br>(n = 39)** |
|---|---|---|
| Female sex, n (%) | 19 (47.5) | 23 (59.0) |
| Age, years | 66.0 ± 9.8 | 67.0 ± 6.7 |
| BMI, kg/m<sup>2</sup> | 29.4 ± 4.0 | 28.4 ± 5.5 |
| Surgery duration, min | 107 ± 25 | 100 ± 15 |
| Intraoperative crystalloid volume, mL | 859 ± 367 | 848 ± 287 |
| Estimated blood loss, mL | 144 ± 81 | 130 ± 63 |
| Baseline KOOS Jr. score | 53 ± 11 | 54 ± 14 |
| Baseline PROMIS Global Physical Health score | 43 ± 7 | 44 ± 8 |
| Baseline PROMIS Global Mental Health score | 49 ± 7 | 52 ± 8 |
| Baseline VR-12 Physical Component Summary score | 31 ± 11 | 32 ± 10 |
| Baseline VR-12 Mental Component Summary score | 56 ± 7 | 56 ± 9 |
| Pain severity score at consent | 3.7 ± 1.8 | 3.5 ± 2.3 |

Values are mean ± SD or n (%). Consistent with CONSORT guidance, significance tests of baseline characteristics are not reported. BMI, body mass index; KOOS Jr., Knee injury and Osteoarthritis Outcome Score for Joint Replacement; PROMIS, Patient-Reported Outcomes Measurement Information System; SD, standard deviation; VR-12, Veterans RAND 12-Item Health Survey.

### 3.2. Primary outcome

Difference in opioid consumption during the first 24 postoperative hours did not reach statistical significance (venlafaxine 22.50 ± 19.69 vs placebo 30.83 ± 30.04 mg MME; mean difference −8.33 mg MME, 95% CI −19.69, 3.02; P = 0.15).

### 3.3. Secondary outcomes (exploratory analyses)

Model-predicted opioid consumption across POD1–7 was lower with venlafaxine (average marginal difference −10.9 mg MME, 95% CI −21.0, −0.9; P = 0.03; Figure 2A). The largest difference occurred on POD7 (venlafaxine 18.3 mg MME, 95% CI 9.8, 26.8; placebo 33.3 mg MME, 95% CI 24.7, 41.9; difference −15.1 mg MME, 95% CI −27.2, −3.0; P = 0.015). The group-by-time interaction was not significant (P = 0.47).

**Figure 2.**
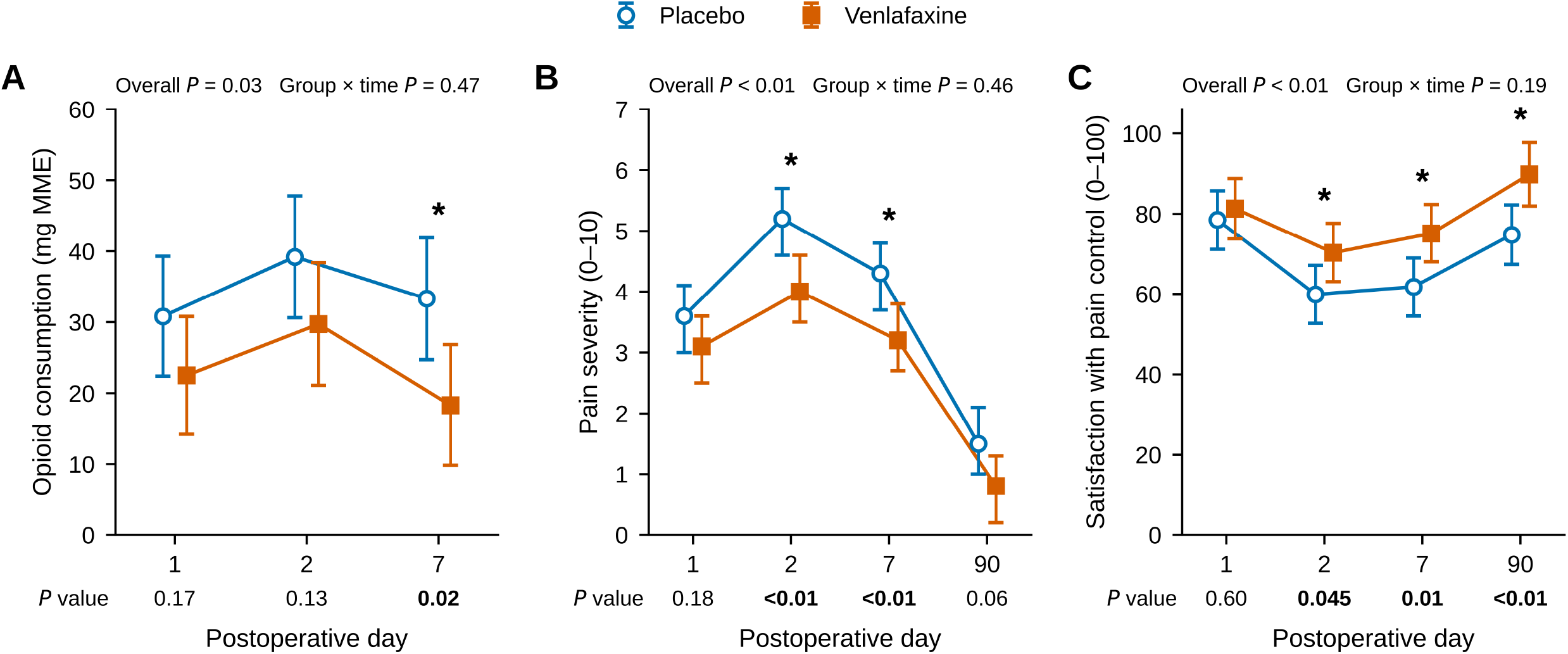
Model-predicted (A) opioid consumption, (B) pain severity and (C) satisfaction with pain control by treatment group. Points (open circles, placebo; filled squares, venlafaxine) and error bars show estimated marginal means and 95% CIs from exploratory mixed-effects repeated-measures models. Points are offset horizontally for clarity, and timepoints are not drawn to scale. P values beneath each timepoint are for the between-group contrast on that day; *P < 0.05 (also shown in bold). Overall P is for the average marginal treatment effect across assessments, and group × time P is for the treatment-by-time interaction. Average marginal differences (venlafaxine − placebo) were (A) −10.9 mg MME (95% CI −21.0, −0.9) across POD1, POD2 and POD7; (B) −0.9 points (95% CI −1.4, −0.3) across POD1, POD2, POD7 and POD90 (3-month follow-up); and (C) +10.4 points (95% CI 2.8, 17.9) across the same assessments. The figure was plotted with code written with the assistance of a generative AI tool (Claude, Anthropic) directly from the model estimates. MME, morphine milligram equivalents; POD, postoperative day.

Pain severity was lower with venlafaxine across all assessments (average marginal difference −0.9 points, 95% CI −1.4, −0.3; P < 0.01; Figure 2B), with no significant group-by-time interaction (P = 0.46). Time-specific contrasts favored venlafaxine on POD2 (−1.2, 95% CI −1.9, −0.4; P < 0.01) and POD7 (−1.0, 95% CI −1.8, −0.3; P < 0.01).

Satisfaction with pain control was higher with venlafaxine by an average of 10.4 points (95% CI 2.8, 17.9; P < 0.01; Figure 2C; group-by-time interaction P = 0.19). Predicted satisfaction was similar on POD1 (81.3 vs 78.5; difference 2.8, 95% CI −7.7, 13.3; P = 0.60) and higher with venlafaxine on POD2 (70.3 vs 59.9; difference 10.5, 95% CI 0.2, 20.7; P = 0.045), POD7 (75.1 vs 61.8; difference 13.4, 95% CI 3.2, 23.6; P = 0.01), and at 3 months (89.8 vs 74.8; difference 15.0, 95% CI 4.2, 25.9; P < 0.01).

At 3 months, opioid-use data were available for 31 of 40 venlafaxine (77.5%) and 35 of 39 placebo participants (89.7%); regular opioid use was reported by one and two participants, respectively. Improvements in patient-reported outcomes were numerically greater with venlafaxine, but no between-group difference was statistically significant (Figure 3). Mean change in KOOS Jr. was 23.0 ± 17.2 vs 16.3 ± 13.8 points (P = 0.09) and in PROMIS Global Mental Health 3.8 ± 5.4 vs 0.9 ± 7.1 points (P = 0.07).

**Figure 3.**
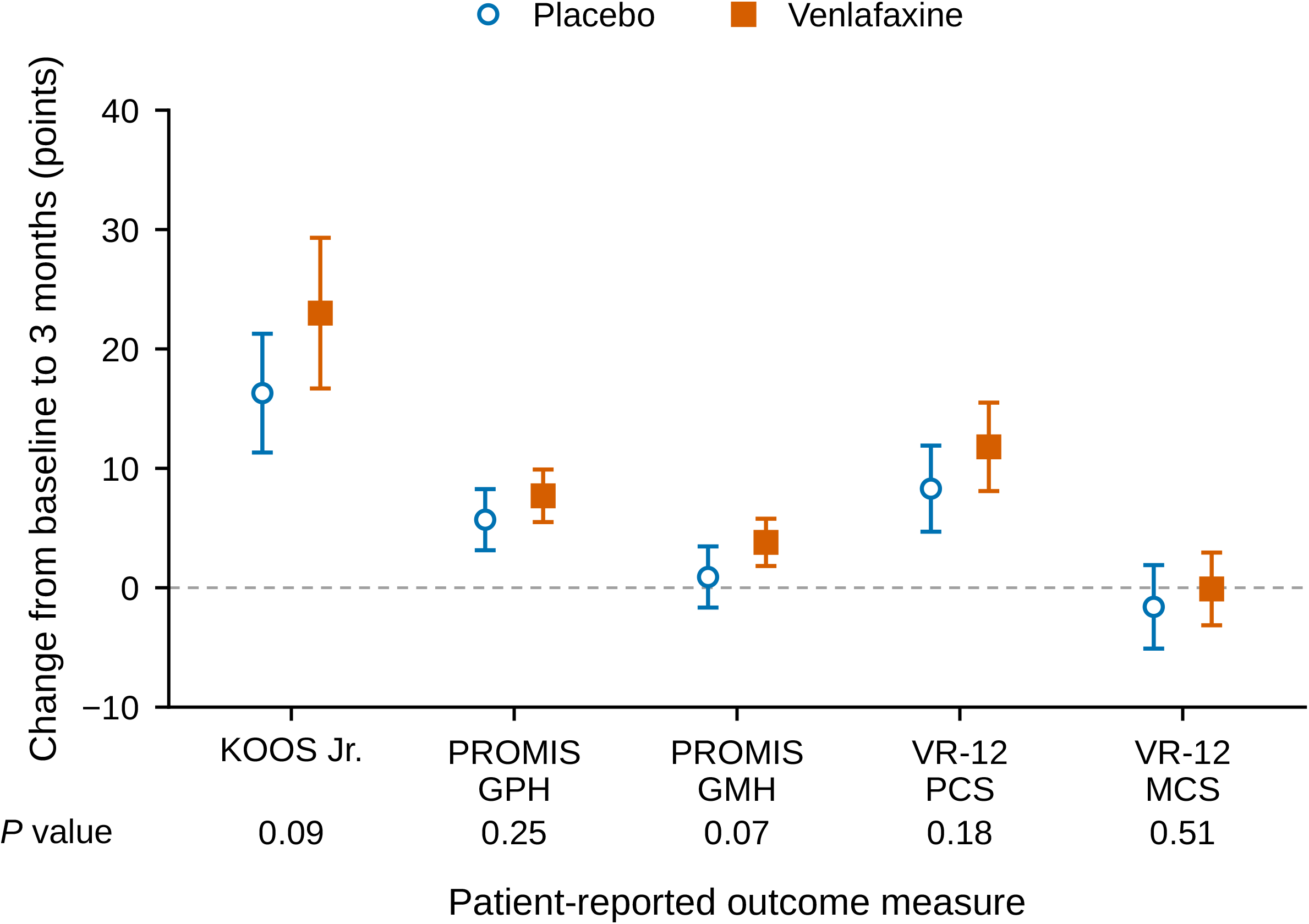
Change in patient-reported outcome measures from baseline to 3 months by treatment group. Participants with paired baseline and 3-month data (placebo, n = 32; venlafaxine, n = 31). Change was calculated as the 3-month minus the baseline score; positive values indicate improvement. Points (open circles, placebo; filled squares, venlafaxine) and error bars show mean change and 95% CIs, offset horizontally for clarity; the dashed line indicates no change. P values beneath each measure are from independent two-tailed t tests of change scores; no between-group difference was statistically significant. The figure was plotted with Python code written with the assistance of a generative AI tool (Claude, Anthropic) directly from the trial summary statistics. GMH, Global Mental Health; GPH, Global Physical Health; KOOS Jr., Knee injury and Osteoarthritis Outcome Score for Joint Replacement; MCS, Mental Component Summary; PCS, Physical Component Summary; PROMIS, Patient-Reported Outcomes Measurement Information System; VR-12, Veterans RAND 12-Item Health Survey.

### 3.4. Adverse events

The proportion of participants reporting at least one adverse event was similar between groups (Table 2).

**Table 2.** Incidence of adverse events during study drug administration.

| **Adverse event, n (%)** | **Venlafaxine<br>(n = 38)** | **Placebo<br>(n = 37)** | **P value<sup>a</sup>** |
|---|---|---|---|
| Any adverse event | 36 (94.7) | 35 (94.6) | 0.98 |
| Constipation or diarrhea | 24 (63.2) | 25 (67.6) | 0.69 |
| Drowsiness/somnolence | 21 (55.3) | 25 (67.6) | 0.27 |
| Nausea or vomiting | 11 (28.9) | 14 (37.8) | 0.41 |
| Dizziness | 17 (44.7) | 17 (45.9) | 0.92 |
| Dry mouth | 22 (57.9) | 23 (62.2) | 0.71 |
| Change in appetite | 16 (42.1) | 14 (37.8) | 0.71 |
| Unusual sweating | 2 (5.3) | 2 (5.4) | 0.98 |
| Visual disturbance | 3 (7.9) | 3 (8.1) | 0.97 |
| Nervousness | 2 (5.3) | 2 (5.4) | 0.98 |
| Any falls | 0 (0.0) | 0 (0.0) | N/A |

Denominators are participants with acute adverse-event data. No serious adverse events were attributed to study medication. <sup>a</sup>Fisher’s exact test or chi-square test, as appropriate. N/A, not applicable.

## 4. Discussion

In this randomized, double-blinded, placebo-controlled trial, venlafaxine 37.5 mg daily for 7 days, started on the day of surgery, did not significantly reduce opioid consumption during the first 24 postoperative hours, the prespecified primary outcome. This result is better read as inconclusive than as evidence of no effect: the point estimate (−8.33 mg MME) slightly exceeded the 7 mg difference prespecified as clinically relevant, but its confidence interval (−19.69, 3.02) includes both a meaningful reduction and a small increase. Opioid consumption was far more variable than assumed, and placebo-group use (30.83 mg) exceeded the planning estimate of 20 mg; at the observed variance, roughly 145 participants per group would have been needed to detect a difference of this size with 80% power. Exploratory effects on opioid consumption, pain, and satisfaction favored venlafaxine but were modest: 10.9 mg MME is roughly 1.5 tablets of oxycodone 5 mg per day, and the 0.9-point reduction in pain severity falls just below the minimal clinically important difference of approximately 1 point [18], with a confidence interval spanning both clinically important and trivial effects.

Because the secondary outcomes are correlated, and satisfaction partly reflects pain itself, their agreement indicates internal coherence rather than independent confirmation. Still, lower pain accompanied lower rather than higher opioid consumption, arguing against analgesic substitution, and inpatient opioid data from medication administration records favored venlafaxine in the same direction.

The closest comparison is a meta-analysis of 13 randomized trials of perioperative duloxetine in hip and knee arthroplasty [14]. Duloxetine reduced pain by 4.6 to 8.9 mm on a 100-mm scale at 24 hours and 2 weeks, below the 10-mm threshold for clinical importance; opioid consumption did not differ significantly at 24 hours (−6.24 MME) but was lower at 48 and 72 hours (−10.58 MME at 72 hours), under extreme between-trial heterogeneity. Our estimates are similar in direction and approximate magnitude. Because different trials contribute to each pooled timepoint, these data do not establish a delayed onset for duloxetine, and our data cannot settle the question for venlafaxine: point estimates were larger after POD1, but no group-by-time interaction was significant, and the trial was not powered to detect one. Opioid consumption in the first 24 hours may also be an insensitive outcome for this drug class. Multimodal regimens that include an adductor canal block substantially reduce opioid requirements after TKA [5], and POD1 fell largely within the expected block duration. In both groups, pain severity and opioid consumption rose from POD1 to POD2, consistent with block resolution, and POD2 was the first assessment at which pain severity differed between groups (Figure 2). Adjuncts layered on regional anesthesia may be tested most informatively after the block has worn off.

Duloxetine trials have begun treatment on the day of surgery [19,20] or days before [21], and pooled analyses combine both approaches [14]; we are not aware of a direct comparison. Day-of-surgery initiation has practical advantages: it is simpler to implement in routine practice, and 10 participants in this trial had surgery canceled or postponed and, under a protocol requiring preoperative dosing, would have been unnecessarily exposed to the study drug. Our regimen of 7 days at the lowest extended-release dose was also shorter than the 14 to 17 days used in those trials.

Venlafaxine’s norepinephrine transporter occupancy rises with plasma concentration, and concentrations produced by 37.5 mg daily fall below those associated with substantial occupancy [9,10,22,23], so noradrenergic adverse effects (hypertension, tachycardia, diaphoresis, insomnia) would be expected to be attenuated [24]. Adverse-event rates were similar between arms, although our adverse-event capture was not designed to detect SNRI-specific effects, and more than 90% of participants in both arms reported at least one event, largely attributable to surgery and opioids.

Higher satisfaction with pain control at 3 months is the hardest finding to interpret. The study drug was stopped on POD7, so this difference cannot reflect ongoing pharmacologic action. Duloxetine has also been reported to improve satisfaction with pain control after TKA [20], but better early recovery, or the way it was recalled, could account for the difference, and chance cannot be excluded. SNRIs may act on the affective dimension of pain [7], but PROMIS Global Mental Health and VR-12 Mental Component Summary scores did not differ between groups, limiting support for a mood-related mechanism. Duloxetine trials have reported the clearest benefit in patients with central sensitization or depressive symptoms [25,26], and central sensitization is common in knee osteoarthritis and predicts worse outcomes after TKA [27,28]. Our population was not screened for these traits, so we cannot determine whether venlafaxine’s effect is similarly concentrated.

### 4.1. Strengths and limitations

The trial was randomized, double-blind, and placebo-controlled, with a registered primary outcome and a standardized background analgesic regimen. Primary outcome data were complete and taken from medication administration records, and follow-up extended to 3 months, covering the period during which persistent postsurgical pain develops [29].

Four limitations bear on these results. First, variability in POD1 opioid consumption was far greater than anticipated (observed SDs 19.69 and 30.04 vs an assumed 10.5 mg MME), so the trial was less precise than planned for its primary outcome. Second, the statistical methods for secondary outcomes were not prespecified, and no analysis was adjusted for multiple comparisons; all secondary findings are exploratory. Third, blinding integrity was not formally assessed; similar adverse-event rates argue against systematic unmasking, but pain and satisfaction remain susceptible to expectation bias. Finally, this was a single-center study.

Dose-ranging studies (75–150 mg daily, where norepinephrine reuptake inhibition becomes more evident) and longer treatment durations could clarify whether benefit can be enhanced.

Future trials should use primary outcomes beyond the first postoperative day, be sized for the variability observed here, consider stratifying by central sensitization, and compare venlafaxine directly with duloxetine to test for a class effect.

## 5. Conclusion

Venlafaxine 37.5 mg daily for 7 days, started on the day of surgery, did not significantly reduce POD1 opioid consumption after primary TKA, the primary outcome. Exploratory analyses showed lower opioid consumption and pain severity during the acute postoperative period and higher satisfaction with pain control. These hypothesis-generating findings support further evaluation of day-of-surgery venlafaxine using endpoints beyond the first postoperative day.

## Data Availability

All data produced in the present study are available upon reasonable request to the authors.

## Abbreviations

ASA: American Society of Anesthesiologists
BMI: body mass index
CI: confidence interval
eGFR: estimated glomerular filtration rate
KOOS Jr.: Knee injury and Osteoarthritis Outcome Score for Joint Replacement
MAOI: monoamine oxidase inhibitor
MCAR: missing completely at random
MME: morphine milligram equivalents
NRS: numerical rating scale
POD: postoperative day
PROMIS: Patient-Reported Outcomes Measurement Information System
SD: standard deviation
SNRI: serotonin–norepinephrine reuptake inhibitor
SSRI: selective serotonin reuptake inhibitor
TKA: total knee arthroplasty
VR-12: Veterans RAND 12-Item Health Survey.

## CRediT authorship contribution statement

Sarah Jingying Zhang: Conceptualization, Funding acquisition, Investigation, Writing – original draft. Kerstin Kolodzie: Data curation, Formal analysis, Writing – review & editing. Brigita Denissa Widiarto: Investigation, Data curation, Writing – review & editing. Khuzaima Rangwalla: Investigation, Data curation, Writing – review & editing. Erik Hansen: Conceptualization, Writing – review & editing. Matthias Behrends: Conceptualization, Supervision, Writing – review & editing. Po-Yi Paul Su: Conceptualization, Supervision, Writing – original draft, Writing – review & editing.

## Declaration of competing interest

Po-Yi Paul Su participates in the Vertex Pharmaceuticals speakers bureau. The other authors declare no financial relationships with any commercial entity related to this article. Off-label use of venlafaxine as a perioperative analgesic is discussed.

## Funding

This work was supported by the Orthopaedic Research and Education Foundation [grant number P0548172], which also covered the cost of study medication. The funder had no role in the design, conduct, analysis, or reporting of the trial, or in the decision to submit the article for publication.

## Data availability

Deidentified participant data underlying the results reported in this article, together with a data dictionary and the statistical analysis code, are available from the corresponding author on reasonable request, subject to institutional data-sharing agreement and institutional review board approval. The trial protocol is available from the corresponding author on request; the registered trial design and outcomes are available at ClinicalTrials.gov (NCT05023278).

## Declaration of generative AI and AI-assisted technologies in the manuscript preparation process

During the preparation of this work the authors used Claude (Anthropic) in order to edit author-written text, adapt the manuscript to journal formatting requirements, and write the code used to plot Figures 2 and 3 from the trial analysis results. After using this tool, the authors reviewed and edited the content as needed and take full responsibility for the content of the published article.

## Acknowledgements

We would like to acknowledge the UCSF Department of Pharmaceutical Services Investigational Drug Services and research coordinators (Harrison Manacsa, Joshua Asiaban, Hyundeok Joo, Mihir Joshi, Christopher Pamacheche, Jocelyn Carpio) for their contributions to this study.

## Notes

### Clinical Trial

NCT05023278

### Author Declarations

Ethics committee/IRB of UCSF gave ethical approval for this work (IRB 20-32595).

